# Scabies diagnosis and management in routine care in Flanders, Belgium: a convergent mixed-methods study

**DOI:** 10.64898/2026.12.21.26371100

**Authors:** Soledad Colombe, Louise Pondant, Theo Cosaert, Phoebe Okeson, Nika Looman, Tanyth E. de Gooyer, Saleh Aljadeeah, Isabel Brosius, Benjamin J. Visser, Maartje van Frankenhuijsen, Lida van Petersen, Katharina Kreppel, Wim Van Bortel, Wouter Dhaeze, Hilde Vochten, Valeska Laisnez, Marie Meudec

## Abstract

**Background:** Scabies incidence has risen across Europe, including in Flanders, Belgium, where presentation in primary care increased by an estimated 15% per year between 2011 and 2023. In Belgium, notification of scabies is restricted to specific cluster types, so routine surveillance data are limited, and diagnostic and management practices in routine care are not well documented. This study describes the frequency of scabies presentations in different healthcare settings in Flanders, along with providers’ diagnostic and management pathways, care practices, and the challenges encountered.

**Methodology/Principal Findings:** We conducted a convergent mixed-methods study in five Flemish cities and their surroundings involving healthcare providers and people affected by scabies. From June 2024 to November 2025, healthcare providers completed a baseline survey on clinical practices, case load and training needs, monthly reports on scabies presentations, and Case Report Forms (CRF) for individual patients. People affected by scabies completed a separate online survey. Semi-structured interviews were conducted with both groups. Quantitative data were analysed descriptively, and interviews were analysed using thematic content analysis. Eighty-two clinicians were included in the baseline survey analysis, with 71 CRFs and 115 monthly reports submitted. The survey among people affected by scabies included 117 respondents. Thirty-three providers and 11 people affected by scabies were interviewed. Most people affected by scabies and CRF patients were under 35 years. Survey respondents of all genders were represented, as were all educational levels. Clinicians (68%) perceived an increase in scabies cases, whereas monthly reports showed a stable caseload. The median delay between symptom onset and diagnosis in the CRF data was 19 days for first infections and 50 days for treatment failure or reinfection. Further 31% of people affected by scabies had initially received another diagnosis. Dermatologists had access to dermatoscopes, whereas most general practitioners relied on clinical assessment. Prescribing practices were diverse. Providers described limited care coordination and expressed needs for training and clear guidelines.

**Conclusions/Significance:** Our findings indicate scabies affects people across demographic groups. Providers face challenges in diagnosis, treatment, and coordination among healthcare professionals, which points to gaps in diagnostics tools, clear guidance, and the organization of care. Accessible diagnostic tools, clear and uniform guidelines, and structured follow-up are needed to support providers and improve care for people affected by scabies.

**Author summary:** Scabies is a skin condition caused by mites that burrow into the skin and cause intense itching. It spreads through close skin contact, and the World Health Organization recognises it as a neglected tropical disease. Although it is often linked to low-income tropical countries, scabies has become more common across Europe, including in Flanders, Belgium. Yet little is known about how healthcare workers there diagnose and treat it. We asked doctors and other healthcare workers, as well as people who had scabies, about their experiences through surveys, patient records and interviews. People with scabies were of all genders and education levels, and most were under 35. Diagnosis often took weeks: typically about 19 days for a first infection and 50 days when treatment had failed or the infection had come back. Almost a third of people were first told they had a different disease. Skin specialists could examine the skin with a dermatoscope, while most general practitioners relied on naked-eye observations. Treatments varied widely, and healthcare workers asked for more training and clear guidelines. Our findings suggest that better diagnostic tools, consistent guidance and follow-up care could help people with scabies get the right treatment sooner.

## Introduction

Scabies is a contagious skin infestation caused by the mite *Sarcoptes scabiei*, which burrows into the skin and lays eggs. The infestation causes an intensely itchy rash that typically worsens at night [1–4]. Complications can include secondary skin infections and, in more severe cases, serious sequelae [5–6]. It affects more than 400 million people annually worldwide, although its true prevalence remains difficult to estimate. The World Health Organization (WHO) estimates that 200 million people are affected at any given time [7]. In 2017, it was added to the WHO list of Neglected Tropical Diseases, reflecting the limited global attention it had previously received [5].

Scabies has historically been associated with tropical and resource-limited regions, particularly areas affected by poverty, overcrowding, or limited access to hygiene facilities [6]. However, recent publications point to a shift in the epidemiology of scabies in Europe, where several countries have reported a marked rise in scabies cases in recent years [5, 8–13]. In Germany, the number of scabies diagnoses among insured persons increased 9-fold between 2009 and 2018 [12]. In the Netherlands, the incidence of diagnosed scabies cases rose from 99 to 1341 episodes per 100 000 patient-years between 2014 and 2023 [13]. Spain has seen one of the largest increases in Europe, with the annual incidence of primary care diagnoses rising almost 50-fold between 2011 and 2023 [5]. Although the observed increase in reported incidence in Europe is well documented, the factors driving this increase remain unclear. Potential contributors include treatment failure and reinfestation [3,5,10,12,14], increased transmission, and population mobility, including tourism, migration and frequent intra-country travel between households and cities [5,8,9,11,12]. At the individual level, exposure may also be driven by high mobility or by extensive social networks facilitating transmission [10,13].

In Belgium, including the region of Flanders, scabies incidence has also risen substantially. A retrospective study revealed a significant increase in scabies incidence across multiple levels of care between 2011 and 2023 [15]. In primary care, cases rose by an estimated 15% per year over this period, with the highest rates in major cities such as Antwerp and Ghent [15]. However, the true burden of scabies in the region remains difficult to assess, as individual cases of scabies are not notifiable [5], and reported cases may underestimate its occurrence.

In addition to these surveillance constraints, heterogeneity in treatment recommendations and clinical practice represents a further challenge. Most existing research on treatment has focused on clinical trials, particularly treatment combinations and treatment of severe cases [16]. The extent of permethrin resistance and treatment failure is still unclear [14,16–19]. Evidence on how care unfolds in practice remains limited, including practical challenges healthcare providers face when applying these treatment protocols in everyday care. In Flanders, treatment guidelines were being revised in March 2025 to establish permethrin, benzyl benzoate, and ivermectin as equivalent first-line options, reflecting the evolving evidence base for scabies treatment [20].

Understanding how scabies is diagnosed and managed in routine healthcare settings is essential to guide prevention and control. This is hampered by the lack of data on the perspective of healthcare providers, including their diagnostic and management pathways, care practices, and the challenges they encounter. The perspective of people affected by scabies is also crucial. Their experiences of seeking and receiving care extend beyond the consultation, to treatment of contacts, hygiene practices, access to medication, and psychosocial support. This study aimed to address these gaps by describing the frequency of scabies presentations in healthcare clinics in Flanders, Belgium and the challenges both healthcare practitioners and people affected by scabies face.

## Methods

This research employed a convergent mixed-methods design. Quantitative and qualitative data were collected concurrently but independently and were analyzed separately. The survey questionnaires and interview guides were developed around the same topics, to allow comparison across components. The two components were then integrated at the interpretation stage. Reporting followed the STROBE guidelines (quantitative component) [21] and the COREQ guidelines [22] (qualitative component).

### Study population

The study was conducted in the Flemish region of Belgium, covering the five most populated cities and their surrounding areas: Antwerp, Ghent, Bruges, Leuven, and Hasselt. The study areas were defined using primary care health zones (“eerstelijnzones”), administrative areas defined within the Flemish healthcare system, and their associated postal codes [23].

Two populations were included in the study: healthcare providers and people affected by scabies.

Eligible healthcare providers were general practitioners, paediatricians, dermatologists, infectious disease clinicians, internists, emergency physicians and outreach healthcare workers. Healthcare providers worked within the selected postal codes, regardless of their level of professional or previous experience with scabies. Medical facilities within the selected postal codes were identified using the National Institute for Health and Disability Insurance (NIHDI) [24], Yellow Pages and Google. Recruitment emails were sent to 2063 healthcare providers and postal mailings to 555 facilities, with periodic reminders to encourage participation. In addition, announcements about the study were sent through the regional scientific association of general practitioners (Domus Medica) and local general practitioner associations (“Huisartsenkringen”). For the qualitative component, providers were also recruited through the research team’s existing contacts and snowball sampling.

We use the term “people affected by scabies” throughout this article to refer to participants with a previous scabies diagnosis, as they were recruited and interviewed outside a clinical care context. The term “patients” is reserved for individuals described in the context of healthcare encounters or clinical records. Eligible participants were adults residing in Flanders who self-reported having a medically confirmed scabies diagnosis within the previous year. They were recruited through flyers distributed to healthcare facilities and pharmacies within the selected postal codes, compiled using Yellow Pages and Google. Flyers presented the eligibility criteria, a QR code to access the survey, and contact details for further information. They were available in English, French, Dutch, Arabic, Dari, and Pashto. Additional recruitment channels included university medical facilities in Antwerp, Ghent, and Leuven, and advertising on the Institute of Tropical Medicine (ITM) website [25]. At the ITM outpatient clinic, participants were identified from a list of patients diagnosed with scabies within the previous year as well as through active recruitment of people visiting the clinic by nurses.

### Data collection methods

#### Quantitative component

Quantitative data were collected between June 2024 and November 2025.

Quantitative data from healthcare providers were collected using three online questionnaires, available in Dutch, French, and English: a baseline survey, Case Report Forms (CRFs), and monthly reports. The baseline survey documented providers’ clinical activity, including patient volume and estimated number of scabies cases seen per month, as well as their diagnostic approaches, treatment preferences, and training and support needs. The baseline survey collected clinicians’ own assessments without reference to specific cases. Providers could opt in at the end of the baseline survey to complete CRFs and/or monthly reports. CRFs were completed for individual patient consultations and captured demographic characteristics, contact tracing, and diagnostic/treatment decisions. Monthly reports recorded the number of scabies cases diagnosed each month, per demographic and epidemiological categories, over a six-month period. Providers could report these numbers as either an exact number or as an estimation (range). In the CRFs and monthly reports, the clinician reported patients’ gender, but it is unknown whether the reported gender reflects the patients’ self-identification or the clinicians’ perception.

An online survey was used to collected data from people currently affected by scabies and those who had scabies in the past. The survey was available in seven languages (English, Dutch, French, Dari, Pashto, Russian and Arabic) and respondents accessed the survey via a link on the recruitment flyer. An episode of scabies was defined as starting with the onset of new symptoms. Respondents with current episode answered questions about it first, and then about their recent previous episode, if any. Respondents with past scabies only answered questions about their last episode, focusing on the last one they remembered if they had had several. In the following, these are referred to as current and past episodes. The survey collected information on symptoms and their duration, healthcare-seeking behavior and access to care, treatment received, and their effectiveness, and challenges encountered. Although primarily quantitative, the survey included an open comment box to capture any additional experiences or details not covered by the questions. At the end of the survey, participants could follow a link to register for an interview if they were interested.

For the purposes of this study, three clinical situations were distinguished. A first infection referred to a patient who had not previously been treated for scabies by the clinician or by another healthcare provider. Treatment failure (also described as recurrent or persistent scabies) referred to the persistence of lesions or itching, the appearance of new lesions or itching, and/or the confirmation of a live mite within two months of the last scabicide prescription. Reinfection referred to the appearance of new lesions or itching, and/or the confirmation of a live mite more than two months after the last scabicide prescription, with an improvement of symptoms in the meantime.

#### Qualitative component

Qualitative interviews were conducted between November 2024 and October 2025.

The qualitative component consisted of three rounds of semi-structured individual interviews with healthcare providers and people affected by scabies. Interview participants were selected from respondents who registered their interest, using purposive sampling to ensure diversity in participant profiles, cities, and gender. The number of interviews was determined by data saturation. Two interview guides were developed, one for each group of participants. The guides retained a stable core structure throughout the study, with additional questions introduced over time to explore emerging themes. Interviews were conducted by two interviewers in Dutch.

The interview guide used with healthcare providers’ explored their clinical experience with scabies, diagnostic processes and challenges and treatment practices. This guide also covered patient profiles (including recurrent infections and treatment adherence difficulties), and barriers/facilitators to treatment success. The interview guide was adjusted to different specialties and to emerging themes during the study (<u>Supplementary File 2</u>).

The interview guide designed for people affected by scabies explored suspected sources of transmission, disclosure to contacts, healthcare-seeking pathways, including delays and misdiagnosis. The guides for people affected by scabies also covered treatment prescribed (medication and hygiene measures), accessibility and cost, as well as the impact of scabies on mental health, social life, work, and economic well-being. Participants were also asked to suggest ways in which health-related and psychosocial support could be improved (<u>Supplementary File 3</u>).

#### Changes in treatment guidelines during the study

The Flemish treatment guidelines were revised in March 2025 to establish permethrin, benzyl benzoate, and ivermectin as equivalent first-line options [20]. In addition, ivermectin became reimbursable in June 2025.

### Ethics

The study was approved by the Institutional Review Board (IRB) of ITM (N. 1755/24, v2.0 11/04/2024) prior to the start of data collection. Two amendments were further approved by the IRB (v 4.0, 15/11/2024; v 5.0 13/01/2025). Online surveys, and all qualitative interviews were preceded by an explanation of the study with written informed consent. People diagnosed with scabies who participated to the qualitative interviews were offered a sleeping bag liner as a gesture for their participation. There was no compensation for participants to the online surveys or for healthcare practitioners.

### Data analysis

Quantitative data were analyzed in R (version 4.4.2). Categorical variables were described as proportions and continuous variables as median and interquartile range. Infectious disease clinicians and internists were combined into a single category for analysis, as each of these two groups had a small number of respondents while working in similar settings. Categorial variables were compared using χ² tests, or Fisher’s exact test when cell counts were small. Continuous variables were compared using Wilcoxon rank-sum test. A p-value below 0.05 was considered statistically significant. All R scripts are stored in a private GitHub repository and are available upon request.

Interviews were transcribed in Dutch using Scribewave and translated into English using a paid institutional version of Claude (Anthropic), allowing for data protection. Dutch transcriptions and English translations were checked for accuracy by the interviewer., and improved when necessary English transcripts were analyzed in Atlas.ti using deductive-inductive thematic content analysis to identify patterns across participant groups and interview rounds. The AI built-in feature in Atlas.ti was not used for data analysis. Open-ended survey responses were coded using the same software and analytical framework, enabling comparison and triangulation across data sources.

Integration took place at interpretation stage. Findings from both strands were compared by theme, by cross-referencing the quantitative results with the qualitative themes on the same topic (e.g., diagnosis, treatment, care coordination). For each topic, we examined whether the two sets of findings converged, complemented each other, or diverged. Qualitative findings were then used to clarify and contextualize the quantitative results.

## Results

### Study participants and characteristics

A total of 120 clinicians responded to the baseline survey. Of those, 15 (13%) reported no scabies patients in the past year and 23 (19%) worked solely outside of the targeted postal codes. The analysis focused on the remaining 82 clinicians. Respondents to the baseline survey were predominantly general practitioners (n=55/82, 67%), followed by dermatologists (n=11/82, 13%) (Figure 1).

**Figure 1:**
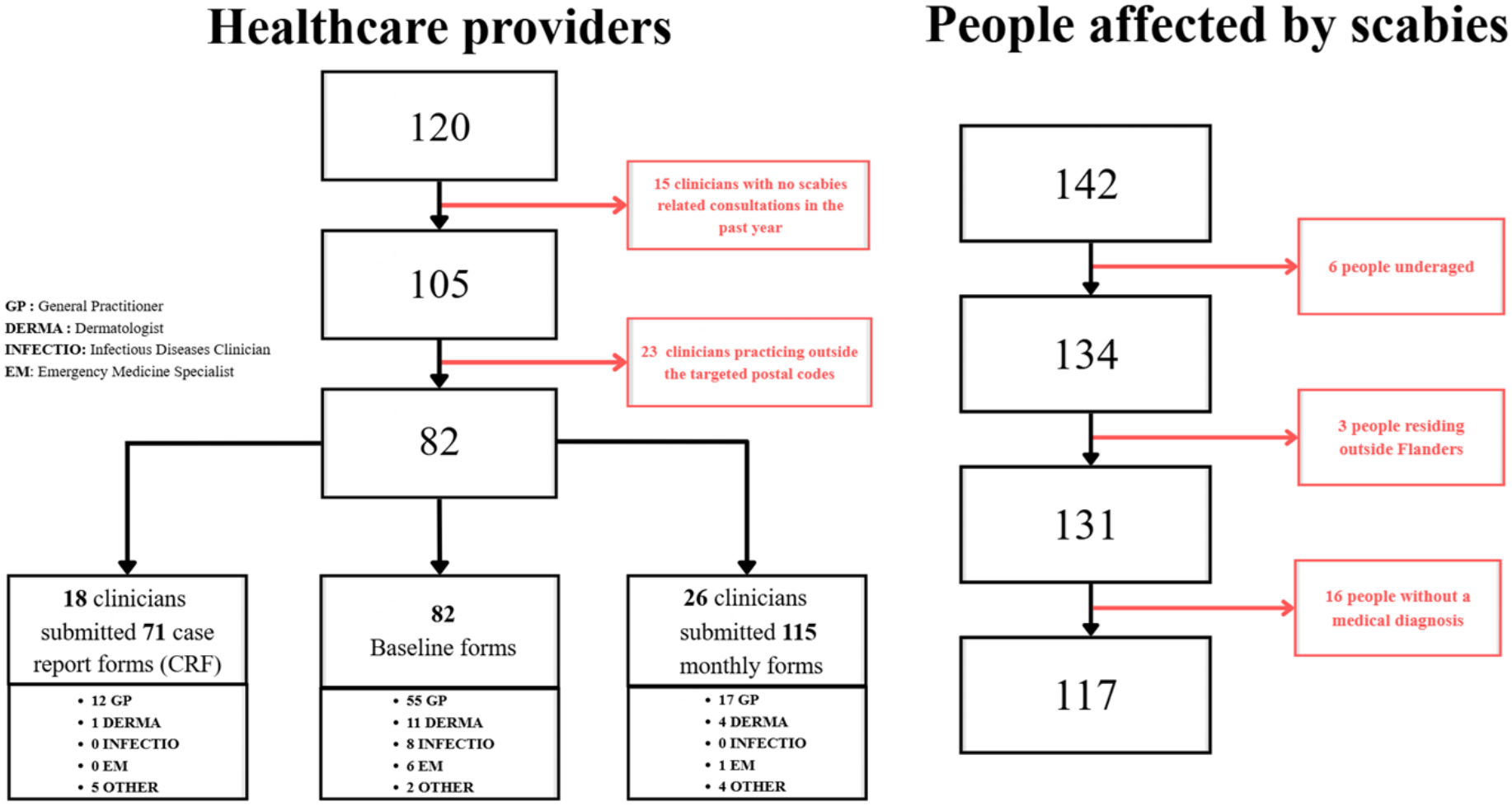
Flowchart of participant selection for the quantitative component, healthcare providers and people affected by scabies, Flanders, Belgium 2024-2025.

Among healthcare providers, respondents had 15 years of clinical experience on average (range: 1 to 45 years). Most (n=70/82, 85%) worked in a single clinical facility, while the remaining 15% worked across two or more facilities (n=12/82), together representing 96 facilities. In addition, 71 CRFs and 115 monthly reports were submitted by 18 and 26 clinicians, respectively.

Thirty-three healthcare providers were interviewed in three rounds (Table 1). Participants came from all five Flemish provinces in the first two rounds and from Antwerp and Limburg (city of Hasselt) in the third. Most were female (n=25/33, 76%).

**Table 1:** Characteristics of healthcare providers interviewed, by interview round, Flanders, Belgium 2024-2025.

|  | **Round 1 (n=7)** | **Round 2 (n=20)** | **Round 3 (n=6)** |
|---|---|---|---|
| **Gender** | 4 women, 3 men | 15 women, 5 men | 6 women |
| **Age** | Ages 30 to 48 | Ages 23 to 57 | Ages 30 to 48 |
| **Localisation** | All five provinces | All five provinces | Antwerp and Limburg |
| **Speciality** | 4 general practitioners,<br>2 dermatologists,<br>1 emergency physician | 9 nurses<br>4 general practitioners,<br>3 coordinators,<br>2 outreach workers,<br>1 dermatologist,<br>1 social worker | 2 hospital hygienists,<br>2 paediatricians,<br>1 general practitioner,<br>1 nurse |

A total of 117 people affected by scabies participated in the online survey (Figure 1). Participants were predominantly female (n=74/117, 63%) and young, most frequently aged 18– 25 years (n=49/117, 42%) and 26–35 years (n=29/117, 25%). Level of educational attainment was generally high, with 58% (n=68/117) holding at least a bachelor’s degree. Nevertheless, participants were represented across all age groups, gender categories and educational levels (Table 2).

**Table 2:** General demographic characteristics of participants in the survey for people affected by scabies, by current or past scabies, Flanders, Belgium 2024-2025.

| **Characteristic** | **Number of respondents with current scabies (percentage)** | **Number of respondents with past scabies (percentage)** | **Number of respondents in total (percentage)** |
|---|---|---|---|
| **Age group of respondents (years)** |  |  |  |
| 18-25 | 18 (44%) | 31 (41%) | 49 (42%) |
| 26-35 | 12 (29%) | 17 (22%) | 29 (25%) |
| 36-55 | 8 (20%) | 19 (25%) | 27 (23%) |
| 56-70 | 1 (2.4%) | 6 (8%) | 7 (6%) |
| 71-80 | 1 (2.4%) | 2 (3%) | 3 (2%) |
| >80 | 1 (2.4%) | 1 (1%) | 2 (2%) |
| **Gender of respondents** |  |  |  |
| Man | 18 (44%) | 24 (32%) | 42 (36%) |
| Woman | 23 (56%) | 51 (68%) | 74 (64%) |
| Unknown | 0 | 1 | 1 |
| **Highest educational degree obtained** |  |  |  |
| No formal education | 0 (0%) | 0 (0%) | 0 (0%) |
| Primary school | 2 (5%) | 2 (2%) | 4 (4%) |
| Secondary school | 13 (32%) | 19 (25%) | 32 (27%) |
| Higher education* | 4 (10%) | 9 (12%) | 13 (11%) |
| Bachelor | 14 (34%) | 21 (28%) | 35 (30%) |
| Master or higher | 8 (20%) | 25 (33%) | 33 (28%) |
| **Province of residence** |  |  |  |
| Antwerp | 20 (48%) | 46 (61%) | 66 (56%) |
| East Flanders | 4 (10%) | 11 (14%) | 15 (13%) |
| Flemish Brabant | 13 (32%) | 13 (17%) | 26 (22%) |
| Limburg | 0 (0%) | 2 (3%) | 2 (2%) |
| West Flanders | 4 (10%) | 4 (5%) | 8 (7%) |
| **Type of housing in which respondents spend most nights** |  |  |  |
| Studio | 1 (2%) | 3 (4%) | 4 (4%) |
| 1 bedroom apartment or house | 4 (10%) | 7 (9%) | 11 (9%) |
| 2 bedroom apartment or house | 12 (29%) | 15 (20%) | 27 (23%) |
| 3 bedroom apartment or house | 17 (42%) | 25 (33%) | 42 (36%) |
| >3 bedroom apartment or house | 4 (10%) | 18 (24%) | 22 (19%) |
| Student dormitories | 3 (7%) | 8 (11%) | 11 (9%) |
| Longterm care facility | 0 (0%) | 0 (0%) | 0 (0%) |
| Asylum centre (Fedasil, Red cross…) | 0 (0%) | 0 (0%) | 0 (0%) |
| Other collective residence | 0 (0%) | 0 (0%) | 0 (0%) |
| Houseless/homeless | 0 (0%) | 0 (0%) | 0 (0%) |
| Unknown | 0 (0%) | 0 (0%) | 0 (0%) |
| **TOTAL** | 41 (100%) | 76 (100%) | 117 (100%) |

*\*Higher education here refers to non-university higher educations institutions: university colleges (hautes écoles in French, hogescholen in Flanders). Access requires a secondary school diploma, but these institutions are distinct from universities.*

Among people affected by scabies, interviews were conducted in three rounds with 11 participants across Flanders. The sample was predominantly female (n=9); one participant identified as female and non-binary, and one as male. Participants were aged between 18 to 47 years (missing for two participants), and resided mainly in Antwerp Province (n=8), followed by East Flanders (n=2) and Flemish Brabant (n=1). Interview length ranged from 34 to 64 minutes.

### Characteristics of scabies presentations to outpatient care in Flanders

At baseline, most practitioners (n=56/82, 68%) reported an increase in scabies cases in recent years. In practice, this translated into one to four scabies-related consultations per month for most clinicians, regardless of their overall patient volume. They also reported significantly more scabies-related consultations in autumn/winter than in spring/summer (p<0.05). However, this pattern was not confirmed by the monthly reports.

Clinicians described their scabies patients as mostly young adults: 91% of clinicians (n=75/82) reported seeing patients aged 19 to 25 years, and 83% (n=68/82) reported seeing patients aged 26 to 35 years. The same pattern was observed in the CRF and monthly data. In the CRFs, most cases (n=49/71, 69%) were aged under 35 years. In the monthly data, where exact numbers were provided, the largest share of cases was 15-25 years-old (40/90, 44%).

In both the CRFs and monthly reports, slightly more men than women were recorded by the clinician (n=40/71, 56% and n=53/94, 56%, respectively).

In the online survey, respondents reporting on a past, resolved infection, described a median symptom duration of 28 days (interquartile range: 13 to 60; range: 2–99 days) and the average number of scabies episodes was two (range: 1 to 5).

### Diagnosis

Among people affected by scabies, the first symptoms that prompted them to seek care were rash/redness (n= 83/117, 71%) and night-time itchiness (n=80/117, 68%). Overall itchiness (n= 75/117, 64%) was reported more often than localized itchiness (n=60/117, 51%) (<u>Supplementary File</u> 4).

Clinicians similarly reported skin lesions like mite burrows (n=80/82, 95%), night-time (n=77/82, 94%) and generalized (n=64/82, 78%) itching as supporting a scabies diagnosis.

People affected by scabies typically consulted their GP first (n= 111/117, 95%). In the survey, they consulted a median of two different providers for a single episode of scabies (interquartile range: 1 to 3; range:1-9). In the interviews, 7 of 11 (64%) participants consulted three or more providers (range: 1 to 10). The delay between symptom onset and diagnosis was a median of 14 days among people affected by scabies for the first time (interquartile range: 7 to 30; range:0 to 90 days). In the CRF data, it was a median of 19 days for first infections (interquartile range: 14 to 34; range: 3 to 100) and 50 days for treatment failure or reinfection (interquartile range: 24.5 to 90; range 2 to 300).

Nearly a third of patients in the CRFs (n= 22/71, 31%) had first received another diagnosis, most often eczema (n=10/22, 45%). In the baseline survey, clinicians, regardless of speciality, also reported difficulties distinguishing scabies from other conditions, most often eczema, bedbug bites and dry skin (Figure 2). Most clinicians (n=72/82, 88%) reported spending on average 15 to 20 minutes per consultation.

**Figure 2:**
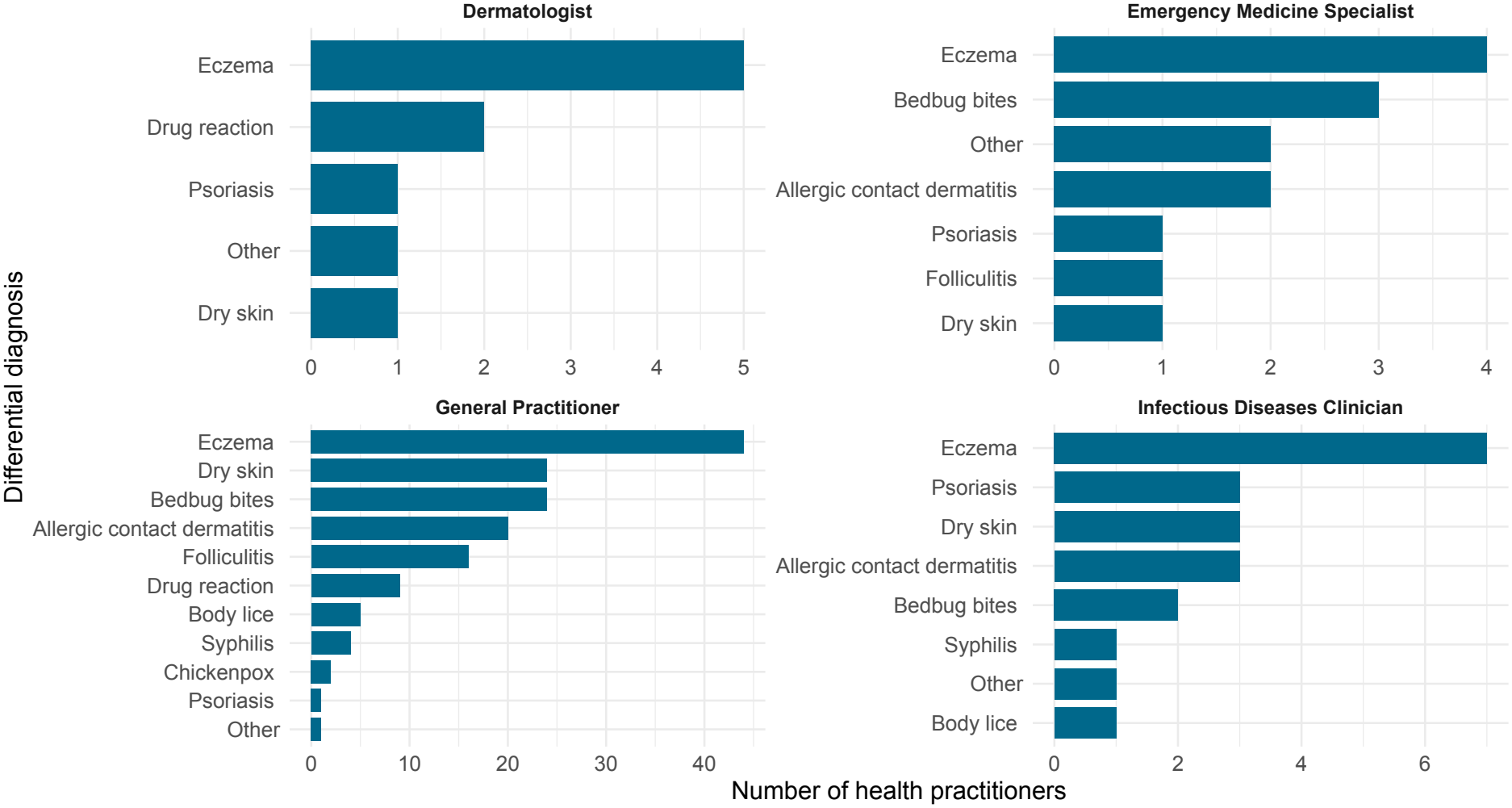
Difficulty distinguishing scabies from other skin conditions, by clinician specialty, baseline survey, Flanders, Belgium 2024-2025

The baseline survey showed differences in diagnostic tools across specialties. Dermatologists reported access to dermatoscopes, while most general practitioners relied primarily on clinical diagnosis (Figure 3). Of the four GPs (n=4/55, 7%) reporting using dermatoscopes, all had more than 10 years of practice.

**Figure 3:**
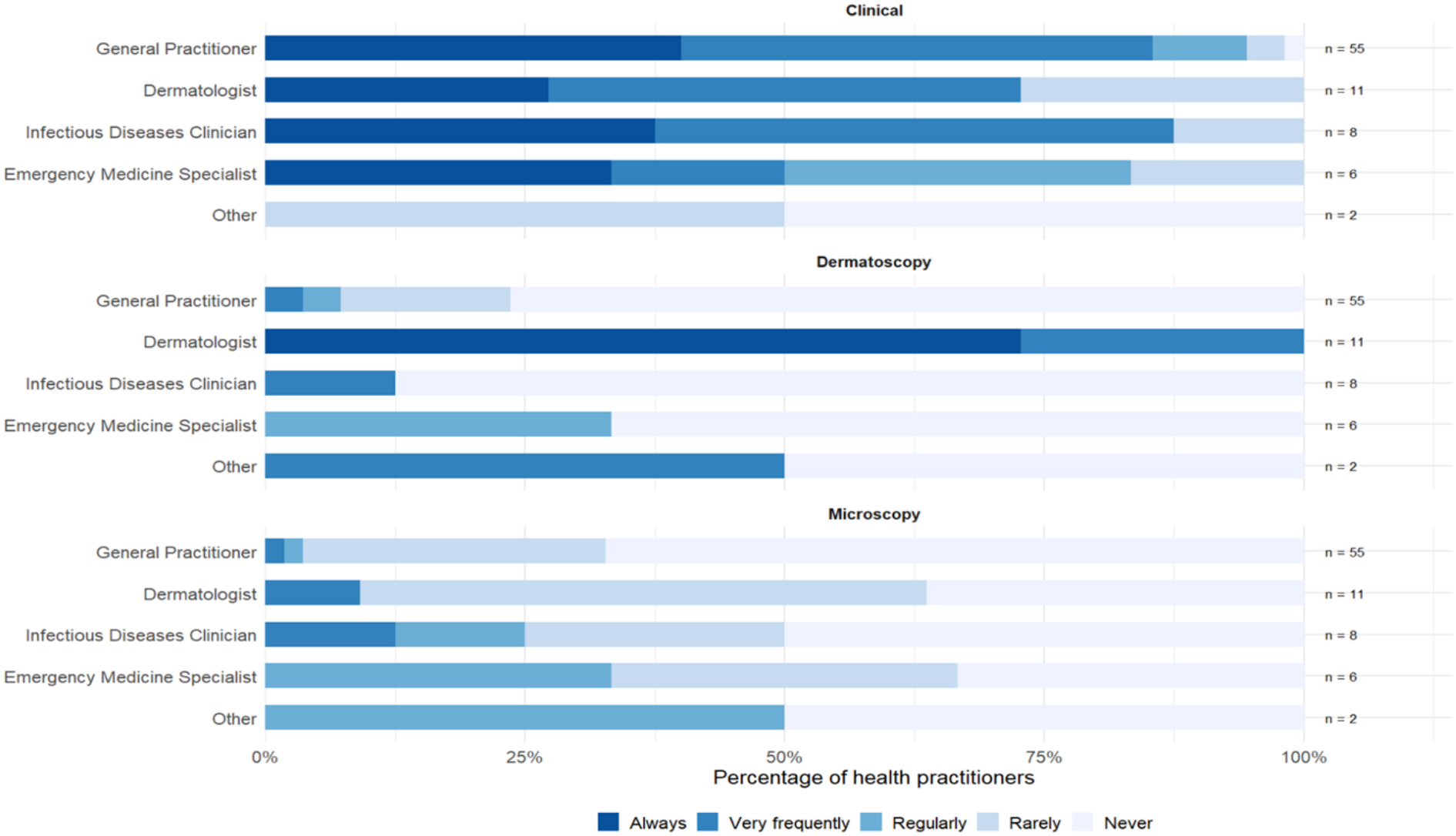
Frequency of use of different diagnostic approaches and confirmation tools by specialty, baseline survey, Flanders, Belgium 2024-2025.

In interviews, general practitioners described basing their diagnosis mainly on patient history, particularly nocturnal itching, combined with clinical examination of skin lesions:

*“I’m mainly basing this [my diagnosis] on that nocturnal itch… when you wake up at night with the itch or the itch is the worst at night, that’s what my story and diagnosis are mainly based on.” (General practitioner, University medical facility, male)*

*“So, I always start by looking at the hands. Typically, there are wounds between the fingers.” (General practitioner with outreach work, male)*

Clinicians however also highlighted challenges in only relying on clinical diagnosis, including persistent itching and presentations that often differed from textbook descriptions:

*“In the literature it looks really nice, those burrows and everything, but I have to admit, in practice, it’s not always that clear.” (General practitioner, University medical facility, male)*

*“When patients come back with complaints of itchiness or recurrences, we actually only start treating again when we see new lesions. Because we see a lot of patients with permanent itching symptoms, simply as a result of irritation from the ointment.” (General practitioner, community health centre, female)*

In the baseline survey, providers were also asked about factors supporting a scabies diagnosis. Among 82 clinicians, 60% (n= 49/82) reported that poor or crowded living conditions supported a scabies diagnosis, and 43% (n=35/82) reported the same for low socioeconomic status. In interviews, some providers described being less likely to suspect scabies in patients perceived as financially affluent or highly educated, as illustrated by one provider:

*“When a sixty-five-year-old banker comes in here with a general itch, I might be more likely to think we should do a lab test… whereas if a fourteen-year-old socially vulnerable person comes in here with general itch, I’m more likely to think of [scabies].” (Emergency physician, university hospital, male)*

One infection prevention nurse described how, in her experience, GPs’ assessments appeared to be shaped by visible markers of socioeconomic status when referring scabies cases. She recounted GPs ruling out scabies in some patients on the basis of their appearance and circumstances:

*“Here are two highly educated people in front of me, uhm who live in a nice house, who are well-groomed: they don’t have scabies” (Public health nurse, infectious disease control, female)*.

For families perceived as having lower socioeconomic status, she described similar visual cues as reinforcing suspicion of scabies:

“*Their clothes, they’re old and worn*“*(Public health nurse, infectious disease control, female)*.

According to the same nurse, these perceptions also affected the urgency of referral. She described GPs calling for specialist support quickly for well-off families, sometimes expressing surprise at the diagnosis:

*“I don’t know how it happened because they’re really well-off people and they don’t have it bad.” (Public health nurse, infectious disease control, female)*

By contrast, in her account, referrals for families perceived as more vulnerable were sometimes delayed by several months, with GPs expressing less concern:

*“[Cases had] already been going on for four months, five months [before referral] […] that’s such a family from whom you expect to have it […] I’m not going to put too much time into that.” (Public health nurse, infectious disease control, female)*

When asked about the group most affected by scabies in their own medical facility, clinicians described a wide range of demographics, ages, ethnicities, and living situations. In contrast to the associations described above, one provider reported that her perception of who is affected had shifted over time, from lower socioeconomic groups and refugees towards a broader population, which she linked to cases in scouting groups:

*“In the beginning I did, you know, see [specific groups]. Then it was more like lower socio-economic classes or more, indeed, refugees. But now I don’t think that anymore. Now, really, since [scabies] has been in the scouts apparently, […] it wouldn’t surprise me if anyone here [in the neighbourhood] had it.” (General practitioner, group medical facility, female)*

### Treatment approach and failure

Healthcare providers demonstrated a stepwise treatment approach, with clear preferences that varied by specialty and clinical experience (Figure 4).

**Figure 4:**
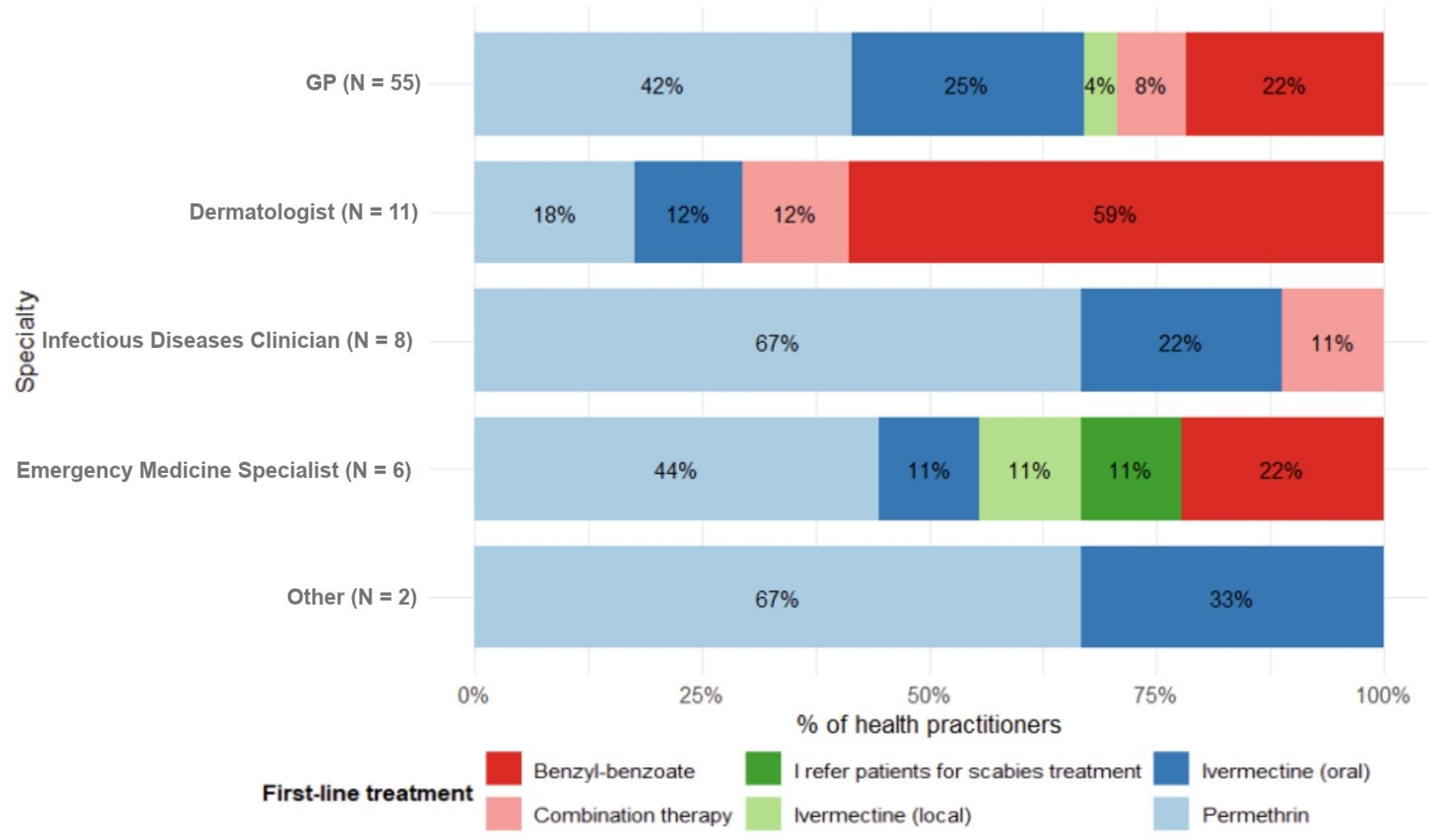
First-line treatment preferences by specialty (N indicates the number of respondents per specialty). Baseline survey (multiple-choice question), Flanders, Belgium 2024-2025.

General practitioners more commonly initiated treatment with topical permethrin, while dermatologists often preferred topical benzyl benzoate as first-line therapy. Infectious disease specialists also predominantly started with topical permethrin.

In interviews, providers linked their treatment preferences to perceptions of treatment effectiveness and emerging mite-resistance patterns. Multiple dermatologists described similar reasoning:

*“My first choice in recent years has actually been benzyl benzoate. I skip Zalvor [permethrin] not because it doesn’t work at all anymore, sometimes you do have someone who is successfully treated. But too often there is reinfection afterwards.” (Dermatologist, female)*

*“Here at the hospital, I usually start [treating scabies] with benzyl benzoate, because I really feel that the permethrin doesn’t work anymore. Not as well as before. So now, I initially prescribe benzyl benzoate.” (Paediatric dermatologist, female)*

Providers expressed reservations about ivermectin, citing its cost, its off-label status and doubts about its effectiveness:

*“Ivermectin is prescribed by the GP, but that is expensive. And it’s off label, so that must be prescribed. People have to get multiple pills for it for an entire family. And if you are an immigrant family with a low income and you have to spend 200 [euros] or more on pills, even if you’re not itching, that is of course not ideal. So with ivermectin I have the idea that that doesn’t work well, either. I don’t think it’s a very nice drug to take either, considering what it actually is.” (Dermatologist, male)*

*“And then it really depends a bit on the patient sitting in front of us. What their resources are… Can they afford medication? Yes or no? Do we go with double treatment when there are suddenly a lot of complaints?” (General practitioner, community health centre, female)*

When asked if ivermectin was considered a sort of emergency solution, one provider said:

*“Yes. The problem with ivermectin is the high cost. And I think it’s just - I don’t trust it much. In our training, they always said that ivermectin is not enough to treat scabies. That you have to combine it with topical treatment. I know there ar studies now that say we should no longer do that. That ivermectin should be sufficient. But it’s still difficult for me to accept that [laughs].” (Paediatric dermatologist, female)*

One practitioner indicated that some municipalities issued informal guidance on treatment choice, outside official guidelines:

*“We got message here from the [the city administration] that the treatment is not permethrin or Zalvor anymore […], but directly benzyl benzoate. But that’s not in any guidelines anywhere, that’s just what the [the city administration] has communicated.” (General practitioner, community health centre, female)*

Treatment challenges were also reported by people affected by scabies. The two most reported were needing help from someone else to apply the treatment (n=43/117, 37%) and insufficient product quantity (n=38/117, 32%).

*“I had to go to two different pharmacies… So I had to get a box and they said: yes, we don’t have enough. You can come back in three days, then it’s delivered. Then I said: no, I will try another pharmacy.” (Person affected by scabies, female)*

Among the 71 CRFs, 30 recorded first infection (42%), 26 treatment failure (37%), 12 reinfection (17%), and 3 recovered follow-ups (4%). Similarly, re-presentations for scabies were reported in 20 of the 55 monthly reports (36%). In 53 reports (96%), clinicians reported an exact patient count: 24 out of 111 (22%) scabies-related consultations were re-presentations. Treatment outcome was known for 18 of the 24 patients (75%). Of these, 15 (83%) had treatment failure.

In interviews, one dermatologist linked re-presentation to the treatment product used:

*Because I think 50% or more of the patients I see with scabies have already been treated with Zalvor. And thus unsuccessfully […] I think I’ve never had patients who came back after being treated with benzyl benzoate. You understand what I’m saying. That’s my experience. […] I’m treating based on that experience.” (Dermatologist, male)*

Other clinicians expressed their impression that treatment resistance contributed to re-presentation:

*“I don’t know. Is there resistance? I’m going to ask you that [laughs]. We do have that impression. I don’t know if it’s proven, but we do have that impression. Because often patients have really done every detail of the treatment to the point, flawlessly, often already multiple times, two to three Zalvor treatments and still [they are]always relapsing. Then you treat them once with benzyl benzoate and they’re rid of it.” (Dermatologist, female)*

Treatment experiences were also examined among people affected by scabies in the online survey. Respondents reported a median of four treatment rounds (interquartile range: 2 to 5; range: 1 to 19), a round defined as a treatment prescribed by their clinician. Oral ivermectin was perceived as effective by 56% of respondents (n=48/86), and as slightly effective and not effective by 22% (n=19/86 for both categories). For topical creams, the corresponding figures were 37% (n= 43/117), 38% (n=45/117), and 32% (n= 35/117). Ivermectin was typically accessed only after topical treatment had failed.

Clinicians rated potential drivers of recurrent or persistent scabies on a scale from 1 (not at all) to 10 (definitely) (<u>Supplementary File 5</u>). Incorrect implementation of hygiene measures received the highest rating (median= 9), followed by problems with application of local treatment and difficulties understanding the treatment or hygiene measures (median= 8). Patients’ socioeconomic status was rated lower (median= 6). In the CRF data, demographic characteristics did not differ between first-time infections and cases of reinfection or treatment failure. In open-text responses concerning drivers of current scabies transmission, healthcare practitioners described circumstances in which hygiene measures were difficult to follow or treatment was not carried out in the same way by everyone in a household.

*“For people who do not have their own washing machine (students, precarious circumstances) or who, for example, only have one pair of sheets, or no bottom sheet, the advice is difficult to follow.”* (Baseline survey)

*“Complex blended families with difficult communication between members, which means that treatment is not carried out correctly for everyone at the same time and the infection therefore continues to spread.”* (Baseline survey)

When CRFs indicated reinfection or treatment failure (n=38/71, 54%) the clinicians were asked about factors contributing to the ineffectiveness of treatment. In 29% (n=11/38) of them, the clinician attributed it to the patient’s difficulty understanding the treatment or hygiene measures, or to incorrect implementation of hygiene measures (n=10/38, 26%). This was explored further in clinician interviews, as illustrated by the following quote:

*“(…) you have a number of people that actually, yes, that want to be treated, but then afterwards, yes, [they are] are nonchalant, in the rules that must be followed. //* Interviewer: Because there are rules that they don’t want to follow? *// Or sometimes they don’t understand them, but usually because they also don’t want to. Usually, it’s really an attitude problem. We notice that.” (Scabies care coordinator, male)*

Other interview with providers described difficulties related to language barriers, complex living situations, and limited support for implementing treatment protocols, rather than patient attitude. Most people affected by scabies themselves also mentioned receiving verbal information during the consultation (n=87/117, 74%) and 50% mentioned receiving a written leaflet (n=59/117).

### Care coordination and continuity

Beyond individual clinical skills, providers identified several system-level challenges affecting scabies management. Care coordination between specialties emerged as a persistent problem, with unclear referral pathways and communication gaps affecting continuity of care, as illustrated by a general practitioner:

*“We work together with a practice in the neighbourhood… But yes, that is of course extra work, right, because you have to pick up the phone as a doctor yourself, do the consultation and that takes a lot of time. We also referred to [a university hospital] a few times, but that was actually often even more difficult because the secretary or an assistant will pick up the phone and has to ask for permission… that’s such a whole, yes, an entire chain that needs to be completed.” (General practitioner, community health centre, female)*

In the baseline survey, 36 of 82 clinicians (44%) reported that at most one-fourth of their scabies patients had previously consulted another provider. Elsewhere in the baseline survey, almost half of clinicians (n=39/82, 48%) reported that none of their scabies patients overall had been formally referred by another provider. Lack of continuity of care was also identified in the CRF data, where only 8 of 38 patients (21%) presenting for reinfection or treatment failure had previously been seen by the same clinician.

A hospital hygienist described unclear role boundaries in patient follow-up:

*“[In some cases] I send an email to the nurses at the Departement Zorg. But I also don’t know if they always have the space to actually do something with that… it’s not really into their scope when it’s then an individual case. So I think that, yes, there’s something missing somewhere there.” (Infection prevention nurse, hospital, female)*

By contrast, some providers described a different coordination model in community health centres, supported by dedicated communication tools:

*“I always make sure that […] I pass on all the information from start to finish. [The family I’m treating] should also review the procedure again, to reduce the margin of error to zero. It is very important [when you are treating] large families that you have the right person in front of you.” (Home-nursing coordinator, male)*

*“[What] goes through an app, through the Siilo app that we use… It is a sort of WhatsApp group for healthcare workers.” (Scabies care coordinator, male)*

### Guidelines and training needs

Healthcare providers across all specialties reported training needs related to scabies management. The most frequent training needs concerned diagnostic methods (n=48/82, 59%), treatment for specific populations (n=47/82, 57%) and contact tracing (n=38/82, 46%). Sixty-eight percent (n=56/82) of practitioners highlighted a need for clear, written guidelines. Support centres (n=32/82, 39%) and in-person workshops (n=22/82, 27%) were the next most valued training formats. In interviews, providers similarly described a lack of clear guidelines (<u>Supplementary File 6</u>).

*“*Interviewer: And are there internal guidelines here in dermatology? *// We try to do that. But it’s also difficult for us to take a position, because we don’t all agree to say… the official guidelines so far say that permethrin should be the first-line treatment, but that’s difficult to prescribe that because I feel it doesn’t work as well anymore. So yes, we don’t have official guidelines here at the Hospital yet.” (Paediatric dermatologist, female)*

Providers also described a need for guidance adapted to real-world constraints, including situations where specialist referral is not accessible:

*“Yes, I think the guidelines should be as practical as possible… […] Like, what if I can’t consult a doctor? Or if I can’t get a dermatologist? What do you do then? Yes, really, more… maybe something more in-depth.” (Infection prevention nurse, hospital, female)*

## Discussion

This study confirmed previous epidemiological findings, namely a predominance of young adults among people affected by scabies and a perceived rise in cases. It also shed light on key challenges that providers and people affected by scabies encounter in diagnosing and treating scabies. These challenges may be relevant to the reported rise in cases, treatment failures, and reinfections.

Younger individuals, particularly those aged 18 to 35 years, were most affected by scabies, both in data from health providers and people affected by scabies’surveys. This is consistent with European studies reporting the highest incidence among adolescents and young adults, with the exact age range varying by country [5,10,12,15,26]. Higher mite exposure in this age group has been linked to frequent social contact, shared housing such as student accommodation, and sharing of clothes and bedding [12,27,28]. Providers reported seeing more scabies presentations in men than women, which is consistent with our previous study [29] and several others [12,30,31]. Whoever, this is not always observed [5,12] and may partly reflect gendered diagnostic bias: across many conditions, women are diagnosed later, misdiagnosed more often, and less often receive a diagnosis after work-up in primary care [32–35]. Whether this applies to scabies remains to be investigated. By contrast, most respondents to the survey for people affected by scabies were women, which may reflect women’s generally higher participation in health surveys and their role in managing household health [36,37].

Educational attainment amongst study participants was generally high, with most participants holding at least a bachelor’s degree. This suggests that scabies is not confined to groups with lower educational attainment. In contrast, many clinicians reported that they were more likely to suspect scabies among individuals with low socioeconomic status or precarious living conditions, while others said they were less likely to suspect it in patients perceived as financially affluent. The literature on implicit bias in healthcare has described similar influences of patients’ social standing and appearance on providers’ diagnostic and treatment decisions [38,39]. Scabies may be particularly susceptible to this kind of bias because of its long-standing association with poverty and poor hygiene [5]. Such assumptions may contribute to delayed diagnosis, although this study did not test this link. Taken together, these findings are consistent with the view that scabies can affect anyone and is not confined to a profile traditionally associated with poverty [5].

Diagnostic difficulties were reported by healthcare providers. These difficulties may partly reflect the challenge of distinguishing scabies from other skin conditions such as eczema or bedbug bites [26,40]. The tools available to resolve such doubt also differ between specialties. General practitioners mostly rely on clinical assessment, which the Flemish Worel review describes as the most widely used approach but also the weakest, noting the absence of a gold standard and few comparisons between techniques [20,41]. This matches providers’ accounts that diagnosis was harder in practice than in textbooks. Dermatologists can also use skin-scraping microscopy and dermatoscopy (sensitivity 98.3%, specificity 88.5% [42]), which Flemish guidance recommends as a second-line tool for doubtful cases [20]. However, most GPs lack the equipment or training to use it [19].

At the time of the study, permethrin was the recommended first-line treatment in Flanders, but prescribing practices varied. General practitioners more often used permethrin as first-line treatment, whereas dermatologists more often used benzyl benzoate. In contrast to interviews with providers, which suggested limited use of ivermectin and reservation about its cost, oral ivermectin was also frequently prescribed, including as first-line treatment by general practitioners, even before it was reimbursed [20]. Such variation is consistent with international data showing a lack of consensus among clinicians on first-line treatment, which has been attributed to differences in drug availability, variations in treatment guidelines between countries and to the lack of robust comparative evidence [43]. In the absence of clear guidance, providers in this study relied on clinical judgment, internal hospital recommendations, or local advice issued by Flemish cities. Since 2025, the Flemish recommendations place permethrin, benzyl benzoate, and ivermectin as equivalent treatment options, with the choice depending on context, contraindications, patient preference, and previous treatment failure [20]. Oral ivermectin is preferred when correct topical treatment is not feasible, for instance in situations of vulnerability, with extensive lesions, or in institutions [20].

Many providers reported reinfections and treatment failures, and several attributed this to a reduction in the effectiveness of permethrin. Among dermatologists, this perception is consistent with the shift towards benzyl benzoate observed in the qualitative data. Claims of permethrin resistance nevertheless warrant caution. A 2020 systematic review reported that permethrin treatment failure rose from 6.7% in studies published before 2011 to 13.7% in those from 2011 onwards [44]. None of the included studies assessed mite susceptibility, so resistance cannot be distinguished from other causes of treatment failure [44]. The increase may instead reflect poor adherence, incorrect application, reinfection, treatment delays of more than a month, infected close contacts, or lack of environmental decontamination [44–46]. Incorrect application appears common: in an observational study using fluorescent-labelled cream, no participant achieved complete body coverage [47]. Providers also attributed treatment failure to patient-related factors. Some had to do with the implementation of treatment, such as difficulties applying topical treatment, incomplete hygiene measures and limited understanding of the information given. Others included broader social factors, such as language barriers, attitude, and socioeconomic status. In addition, patients are asked to follow instructions that, until recently, seemed unclear even to some providers.

Beyond individual clinical skills, providers described challenges at the level of the healthcare system. Care coordination between specialties emerged as a persistent problem, with unclear referral pathways and communication gaps affecting continuity of care. Although scabies should be managed at the level of the household and close contacts, the care described by providers remained centred on the individual patient and relied on informal guidance. Only some providers, working in community health centres, described a more integrated approach to managing households. Because scabies is an infectious disease, coordinated care from diagnosis to follow-up may help to control transmission, and the latest Flemish recommendations emphasize patient support and follow-up [20].

While co-ordinated follow-up is desirable, it must be weighed against the current working conditions of physicians in Belgium. Workload is a widespread concern among Belgian physicians: 75% rate their workload as high or very high, and about half work 50 to 64 hours per week whereas they would prefer to work 38 to 40 hours [48]. For a condition that requires explanations, contact management, and follow-up, such workloads leave little room for tasks beyond the consultation itself. According to our study, consultation time is also limited, and our findings suggest that such tasks often depend on providers’ individual initiative and available time. Responsibility therefore cannot rest on providers alone. The healthcare system could also be adapted to their working conditions and incorporate tools to make these tasks easier, for instance upstream preparatory work, ready-to-use tools and information materials, and well-established protocols and referral pathways.

This study has several limitations. First, participation among providers was low. Of more than 2000 clinicians contacted directly, 120 responded to the baseline survey, and only a small subset contributed to the CRFs and monthly reports. We therefore based most conclusions on the baseline survey, but participants may differ from non-participants in interest in or exposure to scabies, or in available time. Second people affected by scabies were recruited online and the recruitment channel of each participant was not recorded. This strategy may have favoured younger, more educated participants and those with persistent symptoms. Third, we focused on the five largest cities in Flanders and their surroundings, where scabies is considered is more widespread. We may therefore have missed differences in population profiles, access to care, and care pathways in rural and less densely populated areas, for instance in the availability of specialists [15]. As access to care and information differs between urban and rural areas, and survey respondents were concentrated in Antwerp Province, caution is needed when extrapolating these findings to rural areas or other regions. Finally, the Flemish guidelines were updated in March and June 2025, after most data had been collected; although the update clarifies some points, most difficulties identified here are likely to persist.

Despite these limitations, this study has important strengths. It combines the perspectives of providers and of people affected by scabies across different clinical settings, perspectives that are often missing from routine clinical data. In addition, findings from the baseline survey, CRFs and monthly reports were broadly consistent, supporting the robustness of the provider data. The qualitative and quantitative data were largely complementary, with interviews helping to explain survey patterns and bringing depth to the findings.

## Conclusions

Our findings consistently highlight the need for a shift in how scabies is viewed: it is not confined to people in precarious situations, and appears to affect people across age groups, genders, and socioeconomic backgrounds. Providers described diagnosis and treatment as challenging. Clinical diagnosis was often uncertain, dermatoscopy was rarely available in general practice, and providers reported a lack of clear and consistent guidance. For people affected by scabies, this translated into weeks of waiting for a diagnosis and several rounds of treatment.

These difficulties should not be attributed to individual providers or patients. They point to gaps in the tools, guidance, and organization of care, at a time when providers already face heavy workloads. Addressing them calls for a health system that supports providers and patients through resources and coordination, so that the burden does not fall on individuals. Priorities include accessible diagnostic tools and training for general practitioners. They also include nation-wide clear and uniform guidelines adopted by all specialties, structured referral and follow-up pathways, and written information for people affected by scabies. Such measures could help providers recognize and manage scabies earlier and more consistently.

Further research should establish a gold standard for diagnosis at European level. It should also compare diagnostic and treatment approaches, and evaluate environmental measures, whose effectiveness remains uncertain and which are difficult for patients to implement. Together, these steps would give providers a stronger evidence base and people affected by scabies clearer, more consistent care.

## Acknowledgements

We extend our sincere gratitude to all participants who generously shared their experiences and insights for this study, particularly the people affected by scabies who entrusted us with their personal stories, and the healthcare providers who took time from their demanding schedules to contribute to this research. We acknowledge the participating healthcare facilities pharmacies, university health services, and community organizations across Antwerp, Bruges, Ghent, Leuven, and Hasselt for supporting recruitment. We are especially grateful to Romal Samadi for his contribution to translations. We thank the Institute of Tropical Medicine Antwerp for institutional support (particularly Elissa Luymoeyen and Min Dai).

## Supplementary Information

Supplementary information are available in the Supplementary Files below.

## Data availability

The data presented in this study are available on reasonable request from the corresponding author. The data are not publicly available due to privacy restrictions.

## Supplementary Files

Supplementary File 1 – Delimitation of cities and suburbs by primary care health zones and postal codes

Supplementary File 2 – Interview guide with healthcare providers

Supplementary File 3 – Interview guide with people affected by scabies

Supplementary File 4 - First symptoms prompting people affected by scabies to seek medical care, survey for people affected by scabies, Flanders, Belgium 2024-2025

Supplementary File 5 – Potential drivers of recurrent or persistent scabies as perceived by clinicians baseline survey, Flanders, Belgium 2024-2025

Supplementary File 6 – Training needs highlighted by clinicians

## References

1. Departement Zorg Scabiës (uitbraak in collectiviteit) (schurft) [Internet]. Departement Zorg; [cited 2026 november 26]. Available from: https://www.departementzorg.be/nl/infectieziekte/scabies-uitbraak-collectiviteit-schurft

2. Hengge UR, Currie BJ, Jager G, Lupi O, Schwartz RA. Scabies: an ubiquitous neglected skin disease. The Lancet Infectious Diseases 2006; 6: 769–779. 10.1016/S1473-3099(06)70654-5

3. Anderson KL, Strowd LC. Epidemiology, diagnosis and treatment of scabies in a dermatology office. JABFM 2017; 30(1): 78–84. 10.3122/jabfm.2017.01.160190

4. Eshetu DM, Ayele WM, Berihun S, Molla MG, Denekew A. Determinants of scabies among households in Fagita Lekoma district, Northwest Ethiopia: a mixed–method study. Sci Rep 2026;16: 22858. 10.1038/s41598-026-54332-3

5. Fernando DD, Mounsey KE, Bernigaud C, Surve N, Estrada Chávez GE, Hay RJ, et al. Scabies. Nat Rev Dis Primers. 2024;10: 74. 10.1038/s41572-024-00552-8

6. Karimkhani C, Colombara DV, Drucker AM, Norton SA, Hay R, Engelman D, et al. The global burden of scabies: a cross-sectional analysis from the Global Burden of Disease Study 2015. The Lancet Infectious Diseases. 2017;17(12): 1247–1254. 10.1016/S1473-3099(17)30483-8

7. World Health Organization. Scabies [Internet]. Geneva: World Health Organization; 2023 [cited 2026 October 25]. Available from. https://www.who.int/health-topics/scabies#tab=tab_1

8. Delaš Aždaji M, Bešlic I, Gašic A, Ferara N, Pedic L, Lugovic-Mihic L. Increased Scabies Incidence at the Beginning of the 21st Century: What Do Reports from Europe and the World Show? Life. 2022;12(10):1598. 10.3390/life12101598

9. Lugović-Mihić L, Aždajić MD, Filipović SK, Bukvić I, Prkačin I, Grbić D.Š, et al. An Increasing Scabies Incidence in Croatia: A Call for Coordinated Action among Dermatologists, Physicians and Epidemiologists. Slov. J. Public Health. 2020;59(4):264–272. 10.2478/sjph-2020-0033

10. Van Deursen B, Hooiveld M, Marks S, Snijdewind I, van den Kerkhof H, Wintermans B, et al. Increasing incidence of reported scabies infestations in the Netherlands, 2011– 2021. PLoS One. 2022;17:e0268865. 10.1371/journal.pone.0268865

11. Amato E, Dansie LS, Grøneng GM, Blix HS, Bentele H, Veneti L, et al. Increase of scabies infestations, Norway, 2006 to 2018. Eurosurveillance. 2019;24(23):190020. 10.2807/1560-7917.ES.2019.24.23.190020

12. Reichert F, Schulz M, Mertens E, Lachmann R, Aebischer A. Reemergence of Scabies Driven by Adolescents and Young Adults, Germany, 2009–2018. Emerg Infect Dis. 2021;27(6). 10.3201/eid2706.203681

13. Van der Boor SC, Figaroa I, Uijen AA, Raven SFH, Van Jaarsveld CHM. Rising scabies incidence and the growing burden on GPs: a retrospective longitudinal study. BJGP Open. BJGPO.2025.0037. 10.3399/BJGPO.2025.0037

14. Simonart T, Lam Hoai XL. Escalating threat of Drug-Resistant Human Scabies: Current Insights and Future Directions. J Clin Med. 2024;13(18):5511. 10.3390/jcm13185511

15. Laisnez V, Brosius I, Van Bortel W, Meudec M, Janssens A, Madl J, et al. Increasing trend of scabies in Belgium, 2000-2023. Arch Public Health. 2025;83:197. 10.1186/s13690-025-01684-3

16. Bernigaud C, Do-Pham G, Guichard E, Beylot-Barry M, Goujon E, Isnard C, et al. Combined oral ivermectin and 5% permethrin cream to treat severe scabies. N Engl J Med. 2026;394(18):1814–1823. 10.1111/imj.70665

17. Mazzatenta C, Piccolo V, Argenziano G, Bassi A. J Eur Acad Dermatol Venereol. Is Scabies becoming less sensitive to permethrin therapy? J Eur Acad Dermatol Venereol. 2021;35(9):e607–e609. 10.1111/jdv.17339

18. Riebenbauer K, Purkhauser K, Walochnik J, Urban N, Weber PB, Stamm T, et al. Detection of a knockdown mutation in the voltage-sensitive sodium channel associated with permethrin tolerance in Sarcoptes scabiei var. hominis mites. J Eur Acad Dermatol Venereol. 2023;37(11):2355–2361. 10.1111/jdv.19288

19. Marks M, Walker SL. Unpicking the reasons for treatment failure in scabies. Lancet Infect Dis. 2026 Jul 28:S1473-3099(26)00356-7 10.1016/S1473-3099(26)00356-7

20. Domus Medica. Diagnose en behandeling van scabiës [Internet]. Domus Medica; 2025 [cited 2026 Oct 28]. Available from: https://www.domusmedica.be/sites/default/files/bijlagen/cebam-richtlijn-diagnose-en-behandeling-van-scabies-validatieversie-met-stempel-finaal-publicatie.pdf Guideline commissioned by Departement Zorg, in collaboration with Universiteit Gent and WOREL; validated by CEBAM on 21/01/2025.

21. von Elm E, Altman DG, Egger M, Pocock SJ, Gøtzsche PC, Vandenbroucke JP; STROBE Initiative. The Strengthening the Reporting of Observational Studies in Epidemiology (STROBE) statement: guidelines for reporting observational studies. 2007; 370(9596), 1453–1457. 10.1016/S0140-6736(07)61602-X

22. Tong, A., Sainsbury, P., & Craig, J. (2007). Consolidated criteria for reporting qualitative research (COREQ): a 32-item checklist for interviews and focus groups. International journal for quality in health care. 2007;19(6): 349–357. 10.1093/intqhc/mzm042

23. Eerstelijnszones. [internet]. [cited 2026 october 15]. Available from: https://www.eerstelijnszone.be

24. National Institute for Health and Disability Insurance (NIHDI). [Internet]. NIHDI; [cited 2026 november 10]. Available from: https://webappsa.riziv-inami.fgov.be/silverpages/Home/Search/

25. Institute of Tropical Medicine. Scabies study [internet]. Institute Of Tropical Medicine; [cited 2026 october 18]. Available from: https://www.itg.be/en/clinics/scabies-study

26. Lassa S, Campbell MJ, Bennett CE, Epidemiology of scabies prevalence in the U.K. from general practice records, British Journal of Dermatology. 2011;164(6):1329–1334, 10.1111/j.1365-2133.2011.10264.x

27. Bhattacharya K, Ghosh A, Monsivais D, Dunbar RI, Kaski K. Sex differences in social focus across the life cycle in humans. R Soc Open Sci. 2016;3(4):160097. 10.1098/rsos.160097

28. Somra SB, Voeten HA, Lewis-van Disseldorp I, Mevissen FE. Socio-psychological determinants of scabies contact notification among Dutch students: A qualitative study. PLoS Negl Trop Dis. 2025;19(9):e0013471. 10.1371/journal.pntd.0013471

29. Laisnez V, Van Dyck W, Van Bortel W, Meudec M, Janssens A, Madl J, et al. Trends van scabiës in België, 2000-2025: een analyse van meerdere gegevensbronnen [Trends of scabies in Belgium, 2000-2025: an analysis of multiple data sources]. Vlaams Infectieziektebulletin. 2026;(1):3-13.

30. Mikola A, Jokela E, Jokelainen J, Kiviniemi E, Sinikumpu SP, Huilaja L. Clinical presentation of scabies from 1996 to 2022: a retrospective cohort study from Finland. Scand J Prim Health Care. 2025;43(4):859–863. 10.1080/02813432.2025.2511071

31. Tümtürk, M, Cakmak S. Temporal trends in scabies-related emergency department visits: a retrospective trend analysis of 10,994 visits. Ann Med. 2026;58(1) 10.1080/07853890.2026.2718551

32. Westergaard D, Moseley P, Sørup FKH, Baldi P, Brunak S. Population-wide analysis of differences in disease progression patterns in men and women. Nat Commun. 2019;10(1):666. 10.1038/s41467-019-08475-9

33. Wu J, Gale CP, Hall M, Dondo TB, Metcalfe E, Oliver G, et al.. Impact of initial hospital diagnosis on mortality for acute myocardial infarction: a national cohort study. Eur Heart J Acute Cardiovasc Care. 2018;7(2):139–148. 10.1177/2048872616661693

34. Ballering AV, Rosmalen JGM, Olde Hartman TC. Differences between women and men are present in the rate of diagnosed diseases after a diagnostic intervention is conducted in primary care. J Am Board Fam Med. 2022;35(1):73–84. 10.3122/jabfm.2022.01.210289

35. Piccardi C, Detollenaere J, Vanden Bussche P, Willems S. Social disparities in patient safety in primary care: a systematic review. Int J Equity Health. 2018;17(1):114. 10.1186/s12939-018-0828-7

36. Mölenberg FJM, de Vries C, Burdorf A, Van Lenthe FJ. A framework for exploring non-response patterns over time in health surveys. BMC Med Res Methodol. 2021;21:37. 10.1186/s12874-021-01221-0

37. Macias W (2023) Women as American Family’s health advocate, guide, or guardian: a health communication practitioners’ perspective. Front Commun. 2023;8:1273514. 10.3389/fcomm.2023.1273514

38. FitzGerald C, Hurst S. Implicit bias in healthcare professionals: a systematic review. BMC Med Ethics. 2017;18:19. 10.1186/s12910-017-0179-8

39. Job C, Adenipekun B, Cleves A, Gill P, Samuriwo R. Health professionals implicit bias of patients with low socioeconomic status (SES) and its effects on clinical decision-making: a scoping review. BMJ Open 2024;14:e081723. 10.1136/bmjopen-2023-081723

40. Skayem C, Askour M, Gary C, Hemery F, Mahé E, Caux F, et al. Severe scabies: a French multi-centre study involving 95 patients with crusted and profuse disease and review of the literature. Acta Derm Venereol. 2023;103:adv00878. 10.2340/actadv.v103.5351

41. Leung V, Miller M. Detection of scabies: A systematic review of diagnostic methods. Can J Infect Dis Med Microbiol. 2011;22(4):143–146. 10.1155/2011/698494

42. Li FZ, Chen S. Diagnostic accuracy of dermoscopy for scabies. Korean J Parasitol. 2020;58(6):669–674. 10.3347/kjp.2020.58.6.669

43. Paucard L, Chosidow O, Bernigaud C, Walker SL, Marks M. (2024), Worldwide differences in clinical management practices of scabies: A survey using clinical vignettes. J Eur Acad Dermatol Venereol. 2024;38:e165–e168. 10.1111/jdv.19511

44. Mbuagbaw L, Sadeghirad B, Morgan RL, Mertz D, Motaghi S, Ghadimi M, et al. Failure of scabies treatment: a systematic review and meta-analysis. Br J Dermatol. 2024;190(2):163–73. 10.1093/bjd/ljad308

45. Aussy A, Houivet E, Hébert V, Colas-Cailleux H, Laaengh N, Richard C, et al. Risk factors for treatment failure in scabies: a cohort study. Br J Dermatol. 2019;180(4):888–93. 10.1111/bjd.17348

46. Al-Dabbagh J. Scabies treatment failure: beyond drug resistance and toward a multidimensional understanding. J Trop Med. 2026;2026:1377975. 10.1155/jotm/1377975

47. Nemecek R, Stockbauer A, Lexa M, Poeppl W, Mooseder G. Application errors associated with topical treatment of scabies: an observational study. J Dtsch Dermatol Ges. 2020;18(6):554–9. 10.1111/ddg.14122

48. Cellule Planification des professions de soins de santé. Suivi de la force de travail des médecins: nouveaux éléments et impact COVID-19 pour déterminer les quotas médecins 2029-2033 [Internet]. SPF Santé publique, Sécurité de la chaîne alimentaire et Environnement, DG Soins de santé, Service Professions des soins de santé et pratique professionnelle; 2023 [cited 2026 October 26]. Available from: <u>HWF Suivi de la force de travail médecins - Nouveaux éléments et impact COVID-19 pour déterminer les quotas médecins 2029-2033 | Santé Publique</u>

